# Effect of a Psychological Support Nursing Model Based on Social Cognitive Theory on Psychological Status and Rehabilitation Outcomes in Gastroenterology Rehabilitation Patients: A Retrospective Cohort Study

**DOI:** 10.64898/2026.12.20.26371074

**Authors:** Hu Xiaoya, Li Qiong, Zhang Chunyan, Liu Hongmei, Liu Qiong

**Affiliations:** Department of Gastroenterology, Chongqing Kaizhou District People’s Hospital, Chongqing 405400, China; Nursing Department, Chongqing Kaizhou District People’s Hospital, Chongqing 405400, China

**Keywords:** Social Cognitive Theory, psychological support nursing, gastroenterology, rehabilitation period, anxiety, depression, quality of life, retrospective study

## Abstract

**Objective:** To investigate the effects of a psychological support nursing model based on Social Cognitive Theory (SCT) on psychological status, quality of life, and clinical rehabilitation outcomes in patients during the rehabilitation period in the Department of Gastroenterology.

**Methods:** A retrospective study was conducted involving 140 rehabilitation patients admitted to the Department of Gastroenterology of Kaizhou District People’s Hospital of Chongqing between January 2025 and December 2025. According to different nursing interventions, patients were divided into an SCT group (n=70) and a control group (n=70). The control group received routine nursing care, while the SCT group received an SCT-based psychological support nursing intervention in addition to routine care, including psychological status assessment, self-efficacy enhancement, behavioral cognitive intervention, and family/social support integration. Self-Rating Anxiety Scale (SAS), Self-Rating Depression Scale (SDS), Short Form-36 (SF-36) scores, length of hospital stay, complication rate, and nursing satisfaction were compared between the two groups. Statistical analyses were performed using IBM SPSS Statistics version 26.0.

**Results:** No significant differences were observed in baseline characteristics between the two groups (*P*>0.05). After intervention, SAS and SDS scores in the SCT group were significantly lower than those in the control group, with more significant differences observed at the 3-month follow-up (all *P*<0.001). In addition, the SF-36 score in the SCT group was significantly higher than that in the control group [(78.4±7.5) *vs*. (69.2±7.9)], while the length of hospital stay was significantly shorter [(8.6±2.1) days *vs*. (11.2±2.7) days]. The complication rate was significantly lower in the SCT group (8.6% *vs*. 20.0%), and nursing satisfaction was significantly higher [(92.5±4.3) *vs*. (84.1±5.7)] compared with the control group (all *P*<0.05).

**Conclusion:** The psychological support nursing model based on Social Cognitive Theory can significantly improve anxiety and depression, enhance quality of life, shorten hospital stay, reduce complication rates, and improve nursing satisfaction in gastroenterology rehabilitation patients. This nursing model demonstrates favorable clinical application value and broad prospects for promotion.

## 1. Introduction

Digestive system diseases are among the most common chronic diseases encountered in clinical practice, including chronic gastritis, peptic ulcer disease, inflammatory bowel disease, and functional gastrointestinal disorders, with their incidence showing a continuous upward trend in recent years ^[1-3]^. With the development of the biopsychosocial medical model, increasing evidence has demonstrated that digestive diseases are not only characterized by organic injury and physiological dysfunction, but are also closely associated with patients’ psychological status. Long-term disease burden, repeated hospitalization, dietary restrictions, and uncertainty regarding prognosis may lead to varying degrees of anxiety, depression, sleep disturbances, and impaired social functioning ^[4, 5]^. Particularly during the rehabilitation period, although acute symptoms may be relieved, patients often continue to experience considerable psychological stress due to prolonged disease duration, risk of recurrence, and lifestyle changes, thereby affecting recovery and quality of life.

Previous studies have shown that negative psychological states can influence gastrointestinal function through neuroendocrine–immune regulatory pathways, further aggravating gastrointestinal symptoms and forming a vicious cycle of “psychological stress–gastrointestinal dysfunction– symptom exacerbation.” ^[6, 7]^ Anxiety and depression may not only reduce treatment compliance, but also prolong hospital stay, increase the risk of complications, and adversely affect long-term prognosis. Therefore, implementing effective psychological support nursing during the rehabilitation period of gastroenterology patients is of great significance for improving psychological status, promoting recovery, and enhancing quality of life.

At present, nursing care for gastroenterology patients mainly focuses on disease management and basic life care, while psychological needs receive relatively insufficient attention ^[8]^. Traditional psychological nursing interventions are often limited to general health education and simple emotional comfort, lacking systematic, theoretical, and individualized intervention frameworks ^[9-11]^, making it difficult to achieve sustained improvement in patients’ psychological and behavioral status. In addition, previous nursing studies have mainly focused on short-term changes in single emotional indicators, whereas comprehensive evaluations of behavioral change, self-efficacy enhancement, and long-term rehabilitation outcomes remain limited ^[12, 13]^. Therefore, establishing a comprehensive nursing model integrating psychological adjustment, behavioral reinforcement, and social support has become an important research direction in gastroenterology nursing.

Social Cognitive Theory (SCT), proposed by Albert Bandura ^[14]^, emphasizes the dynamic interaction among individual behavior, cognition, and environment, and suggests that self-efficacy, observational learning, and social support are important determinants of health behavior change. In recent years, SCT has been widely applied in chronic disease management, rehabilitation nursing, and health behavior interventions, demonstrating favorable effects in improving treatment compliance, self-management ability, and psychological adaptation. Compared with traditional nursing models, SCT-based nursing interventions place greater emphasis on enhancing patients’ active behavioral changes and psychological regulation abilities ^[15, 16]^. By strengthening self-efficacy, improving emotional cognition, and integrating family and social support resources, SCT-based interventions promote positive rehabilitation behaviors among patients. However, studies regarding the application of SCT-based psychological support nursing in gastroenterology rehabilitation patients remain relatively limited, particularly in real-world clinical settings.

Therefore, this retrospective study aimed to investigate the effects of a psychological support nursing model based on Social Cognitive Theory in patients during the rehabilitation period in the Department of Gastroenterology, with particular focus on its impact on anxiety, depression, quality of life, and clinical rehabilitation outcomes, in order to provide theoretical evidence and practical references for optimizing and promoting psychological support nursing models in gastroenterology practice.

## 2. Materials and Methods

### 2.1 Study Population

This retrospective cohort study included patients who were hospitalized and entered the rehabilitation management stage in the Department of Gastroenterology of Kaizhou District People’s Hospital of Chongqing between January 2025 and December 2025. Clinical data and nursing records were collected through the hospital electronic medical record system. According to different nursing intervention models, patients were divided into a psychological support nursing group based on Social Cognitive Theory (SCT group) and a routine nursing group (control group).

A total of 140 patients were enrolled, including 70 patients in the SCT group and 70 patients in the control group. All patients completed nursing interventions during hospitalization and a 3-month follow-up after discharge.

This study was approved by the Ethics Committee of Kaizhou District People’s Hospital of Chongqing (Approval No. KZPH-2025-GI-021). As this was a retrospective study using anonymized clinical data, the requirement for informed consent was waived.

### 2.2 Inclusion and Exclusion Criteria

#### 2.2.1 Inclusion Criteria

(1) Age ≥18 years; (2) Diagnosed with digestive system diseases, including chronic gastritis, peptic ulcer disease, inflammatory bowel disease, and functional gastrointestinal disorders; (3) Stable condition and entering the rehabilitation stage; (4) Complete nursing records and follow-up data available during hospitalization; (5) Ability to independently complete anxiety, depression, and quality-of-life assessments.

#### 2.2.2 Exclusion Criteria

(1) History of severe psychiatric disorders, such as schizophrenia or bipolar disorder; (2) Presence of obvious cognitive dysfunction or language communication disorders; (3) Complicated with severe cardiac, hepatic, or renal failure, or malignant tumors; (4) Receipt of other systematic psychological therapy or psychotropic drug intervention during hospitalization; (5) Incomplete clinical data or loss to follow-up.

### 2.3 Nursing Interventions

#### 2.3.1 Control Group

Patients in the control group received routine nursing care in the Department of Gastroenterology, including condition monitoring, basic life care, medication guidance, dietary management, and health education. The nursing content mainly focused on disease treatment and lifestyle guidance without systematic psychological support intervention.

#### 2.3.2 SCT Group

In addition to routine nursing care, patients in the SCT group received a psychological support nursing model based on Social Cognitive Theory. The intervention mainly included four components: psychological status assessment, self-efficacy enhancement, behavioral cognitive intervention, and integration of family and social support.

##### (1) Psychological Status Assessment

After admission, trained nursing staff assessed patients’ psychological status using the Self-Rating Anxiety Scale (SAS) ^[17]^ and Self-Rating Depression Scale (SDS) ^[18]^. Individualized psychological profiles were established according to disease characteristics, previous psychological conditions, and subjective emotional experiences.

##### (2) Self-Efficacy Enhancement Intervention

Based on the core principles of Social Cognitive Theory, patients’ confidence in disease rehabilitation was enhanced through disease-related education, sharing of successful rehabilitation cases, and staged goal setting. Nursing staff adopted positive feedback and behavioral reinforcement strategies to improve patients’ self-efficacy in disease management and rehabilitation behaviors. For patients with significant emotional fluctuations, one-to-one communication was conducted to help establish positive rehabilitation cognition and encourage active participation in disease management.

##### (3) Behavioral Cognition and Emotional Regulation Intervention

Nursing staff guided patients to identify negative cognitive patterns and correct inappropriate disease perceptions through cognitive-behavioral approaches. For patients with obvious anxiety symptoms, psychological adjustment methods such as breathing relaxation training, progressive muscle relaxation training, and emotional expression were applied. In addition, regular health education activities were conducted to guide patients in establishing healthy behavioral patterns, including regular diet, moderate exercise, and good sleep habits.

##### (4) Integration of Family and Social Support

Nursing staff actively communicated with patients’ family members and instructed them to provide emotional support and rehabilitation companionship to improve family support. Patients were also encouraged to participate in peer communication and rehabilitation mutual-support activities to enhance their sense of social belonging and psychological adaptation.

### 2.4 Observation Indicators

#### 2.4.1 General Clinical Data

General clinical data including age, sex, body mass index (BMI), smoking history, alcohol consumption history, disease type, and disease duration were collected.

#### 2.4.2 Assessment of Anxiety and Depression

The Self-Rating Anxiety Scale (SAS) and Self-Rating Depression Scale (SDS) were used to evaluate patients’ psychological status.

Both SAS and SDS contain 20 items, with higher scores indicating more severe anxiety or depression. Assessments were performed at admission, discharge, and 3 months after discharge.

#### 2.4.3 Quality of Life Assessment

The Short Form-36 (SF-36) ^[19]^ questionnaire was used to evaluate patients’ quality of life, including physical functioning, emotional functioning, social functioning, vitality, and other dimensions. Higher scores indicated better quality of life.

#### 2.4.4 Clinical Rehabilitation Indicators

Average length of hospital stay and complications during the rehabilitation period were recorded, including gastrointestinal bleeding, aggravated abdominal pain, and gastrointestinal dysfunction.

#### 2.4.5 Nursing Satisfaction Assessment

A self-designed hospital nursing satisfaction questionnaire ^[20]^ was used for evaluation, including nursing attitude, communication ability, effectiveness of psychological support, and overall nursing quality. The total score was 100 points, with higher scores indicating higher satisfaction.

### 2.5 Data Collection and Follow-up

All clinical data were obtained from the hospital electronic medical record system and nursing record system. Two researchers independently extracted and verified the data to ensure accuracy. Patients completed a 3-month follow-up through outpatient visits and telephone interviews after discharge, during which changes in psychological status and quality of life were recorded.

### 2.6 Statistical Analysis

Statistical analyses were performed using IBM SPSS Statistics version 26.0. Measurement data conforming to normal distribution were expressed as mean ± standard deviation 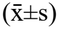, and comparisons between groups were performed using the independent-samples *t*-test. Non-normally distributed data were expressed as median (P25, P75), and comparisons between groups were conducted using the Mann–Whitney *U* test, with Z values reported as statistical indicators. Categorical data were expressed as frequency and percentage, and comparisons between groups were performed using the chi-square (χ^2^) test or Fisher’s exact test. All statistical tests were two-sided, and P<0.05 was considered statistically significant.

## 3. Results

### 3.1 Comparison of General Clinical Data Between the Two Groups

A total of 140 patients during the rehabilitation period in the Department of Gastroenterology were included in this study, including 70 patients in the SCT group and 70 patients in the control group. All patients successfully completed hospitalization treatment and the 3-month follow-up. Baseline comparisons showed no statistically significant differences between the two groups in age, sex, BMI, smoking history, alcohol consumption history, disease duration, or baseline psychological status scores (all *P*>0.05), indicating good comparability between the two groups (Table1).

**Table 1.** Comparison of Baseline Characteristics Between the Two Groups.

| Variable | SCT Group (n=70) | Control Group (n=70) | Statistical Value | *P* |
|---|---|---|---|---|
| Age (years) | 54.2 ± 11.3 | 55.1 ± 10.8 | Z=0.465 | 0.642 |
| Male sex [n (%)] | 39 (55.7) | 41 (58.6) | χ<sup>2</sup>=0.118 | 0.728 |
| BMI (kg/m<sup>2</sup>) | 23.8 ± 2.9 | 24.1 ± 3.1 | Z=0.596 | 0.551 |
| Smoking history [n (%)] | 21 (30.0) | 24 (34.3) | χ<sup>2</sup>=0.295 | 0.589 |
| Alcohol consumption history [n (%)] | 18 (25.7) | 20 (28.6) | χ<sup>2</sup>=0.148 | 0.701 |
| Disease duration (months) | 15.7 ± 5.4 | 16.2 ± 5.8 | Z=0.521 | 0.603 |
| Baseline SAS score | 58.3 ± 7.2 | 57.6 ± 7.5 | Z=0.548 | 0.584 |
| Baseline SDS score | 56.9 ± 6.8 | 57.2 ± 7.1 | Z=0.252 | 0.801 |
| Baseline SF-36 score | 61.5 ± 8.3 | 60.9 ± 8.1 | Z=0.429 | 0.669 |

### 3.2 Comparison of Anxiety Status Between the Two Groups

No significant difference in SAS scores was observed between the two groups at admission (*P*>0.05). After nursing intervention, anxiety status improved in both groups, while the improvement was more pronounced in the SCT group. At discharge and 3 months after discharge, SAS scores in the SCT group were significantly lower than those in the control group, with statistically significant differences (all *P*<0.001)(Table2).

**Table 2.**
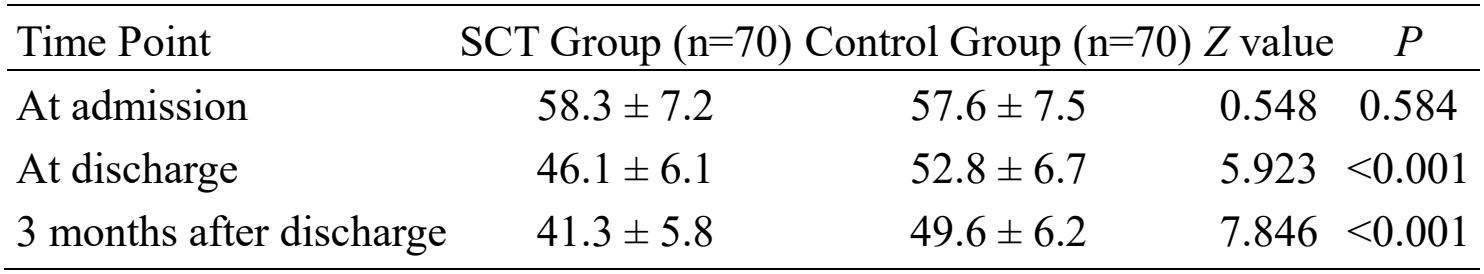
Comparison of SAS Scores Between the Two Groups 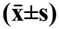.

### 3.3 Comparison of Depression Status Between the Two Groups

No significant difference in SDS scores was found between the two groups at admission (*P*>0.05). Following intervention, depression status improved in both groups, whereas the improvement was significantly greater in the SCT group. At discharge and 3 months after discharge, SDS scores in the SCT group were significantly lower than those in the control group (all *P*<0.001)(Table3).

**Table 3.** Comparison of SDS Scores Between the Two Groups 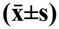.

| Time Point | SCT Group (n=70) | Control Group (n=70) | Z value | *P* |
|---|---|---|---|---|
| At admission | 56.9 ± 6.8 | 57.2 ± 7.1 | 0.252 | 0.801 |
| At discharge | 45.2 ± 5.9 | 51.7 ± 6.4 | 6.114 | <0.001 |
| 3 months after discharge | 40.8 ± 5.5 | 48.3 ± 6.0 | 7.528 | <0.001 |

### 3.4 Comparison of Quality of Life Between the Two Groups

No statistically significant difference in SF-36 scores was observed between the two groups at admission (*P*>0.05). After nursing intervention, quality of life improved in both groups, with a more significant improvement observed in the SCT group. At 3 months after discharge, the SF-36 score in the SCT group was significantly higher than that in the control group (*P*<0.001)(Table4).

**Table 4.** Comparison of SF-36 Scores Between the Two Groups 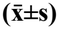.

| Time Point | SCT Group (n=70) | Control Group (n=70) | Z value | *P* |
|---|---|---|---|---|
| At admission | 61.5 ± 8.3 | 60.9 ± 8.1 | 0.429 | 0.669 |
| At discharge | 71.6 ± 7.9 | 65.4 ± 8.2 | 4.562 | <0.001 |
| 3 months after discharge | 78.4 ± 7.5 | 69.2 ± 7.9 | 6.318 | <0.001 |

### 3.5 Comparison of Clinical Rehabilitation Outcomes Between the Two Groups

The average length of hospital stay in the SCT group was significantly shorter than that in the control group. In addition, the complication rate in the SCT group was significantly lower, while nursing satisfaction scores were significantly higher compared with the control group. All differences were statistically significant (all *P*<0.05)(Table5).

**Table 5.** Comparison of Clinical Rehabilitation Outcomes Between the Two Groups.

| Variable | SCT Group (n=70) | Control Group (n=70) | Statistical Value | *P* |
|---|---|---|---|---|
| Length of hospital stay (days) | 8.6 ± 2.1 | 11.2 ± 2.7 | Z=6.214 | <0.001 |
| Complication rate [n (%)] | 6 (8.6) | 14 (20.0) | χ<sup>2</sup>=4.172 | 0.041 |
| Nursing satisfaction score | 92.5 ± 4.3 | 84.1 ± 5.7 | Z=9.126 | <0.001 |

## 4. Discussion

With the continuous development of the biopsychosocial medical model, increasing attention has been paid to the role of psychological factors in the occurrence, progression, and rehabilitation of chronic diseases. Patients with digestive system diseases often experience varying degrees of anxiety, depression, and other negative emotions due to prolonged disease duration, recurrent symptoms, and decreased quality of life. Negative psychological states may further affect gastrointestinal motility, visceral sensitivity, and immune-inflammatory responses through the brain–gut axis, thereby forming a vicious cycle. Therefore, implementing systematic psychological support nursing during the rehabilitation stage of gastroenterology patients is of great clinical significance for improving psychological status and promoting disease recovery.

In the present study, a psychological support nursing model based on Social Cognitive Theory (SCT) was established, and its clinical effects in patients during the rehabilitation period in the Department of Gastroenterology were evaluated using a retrospective study design. The results demonstrated that after SCT-based psychological support nursing intervention, patients showed significantly reduced anxiety and depression scores, markedly improved quality of life, shortened length of hospital stay, reduced complication rates, and enhanced nursing satisfaction. These findings suggest that SCT-based psychological support nursing can effectively improve overall rehabilitation outcomes in gastroenterology rehabilitation patients.

The present study demonstrated that SAS and SDS scores in the SCT group at discharge and 3 months after discharge were significantly lower than those in the control group, indicating that SCT-based psychological support nursing effectively alleviated anxiety and depression. This effect may be associated with the core concept of Social Cognitive Theory ^[21-23]^, which emphasizes the dynamic interaction among cognition, behavior, and environment. Traditional nursing models mainly focus on the disease itself, whereas SCT places greater emphasis on patients’ subjective cognition and behavioral changes. By enhancing self-efficacy, strengthening positive behavioral feedback, and improving social support, SCT-based interventions may promote patients’ psychological adaptability. Particularly during the rehabilitation stage, patients are often concerned about disease recurrence, treatment effectiveness, and recovery of normal life, making them more vulnerable to negative emotions ^[24, 25]^. Through disease education, rehabilitation case sharing, and cognitive-behavioral guidance, nursing staff can effectively help patients establish positive rehabilitation cognition and reduce psychological stress caused by uncertainty regarding the disease. In addition, SF-36 scores in the SCT group were significantly higher than those in the control group, suggesting that SCT-based psychological support nursing not only improved psychological status but also further enhanced patients’ quality of life. Quality of life is an important indicator reflecting overall health status and is influenced not only by disease severity but also by emotional status, social support, and behavioral adaptability ^[26]^. The SCT-based nursing model established in this study provided systematic psychological support interventions that helped patients develop healthy lifestyles, improve self-management ability, and strengthen family and social support, thereby promoting recovery of social functioning and overall quality of life on the basis of psychological improvement.

Notably, the present study also found that the SCT group had a significantly shorter hospital stay and lower complication rate than the control group. Previous studies have suggested that negative emotions may affect gastrointestinal functional recovery through neuroendocrine and immune-inflammatory pathways ^[27-29]^, thereby increasing the risk of disease recurrence and complications. Anxiety and depression may also reduce treatment compliance and the implementation of healthy behaviors, ultimately delaying rehabilitation ^[30]^. In this study, the SCT-based nursing model enhanced patients’ behavioral cognition and self-management ability, improved adherence to treatment and rehabilitation plans, and alleviated negative emotional states, which may have further promoted disease recovery and reduced complication risks.

Nursing satisfaction is an important indicator for evaluating nursing quality. In the present study, nursing satisfaction scores in the SCT group were significantly higher than those in the control group, indicating a high level of patient acceptance of the SCT-based psychological support nursing model. This may be attributed to the individualized psychological care provided by this model, which emphasized active communication, emotional support, and family participation, thereby improving patients’ nursing experiences and satisfaction with nursing services. These findings also indicate that modern nursing models are gradually shifting from a “disease-centered” approach toward a “patient-centered” approach, and that psychological support nursing plays an important role in improving overall nursing quality.

Compared with traditional psychological nursing ^[31, 32]^, this study has several innovative aspects. First, this study systematically applied Social Cognitive Theory to psychological support nursing during the rehabilitation period in gastroenterology patients and established a comprehensive nursing model including psychological assessment, self-efficacy enhancement, behavioral cognitive intervention, and integration of family and social support. This enriched the theoretical framework of psychological nursing in gastroenterology. Second, this study not only focused on short-term emotional improvement but also comprehensively evaluated multidimensional clinical outcomes, including quality of life, hospital stay, complications, and nursing satisfaction, thereby providing a more comprehensive assessment of the practical effects of psychological support nursing. Furthermore, this study was based on real-world clinical data and retrospective analysis, making the findings more reflective of actual clinical practice and providing valuable practical references.

Nevertheless, several limitations should be acknowledged. First, this was a single-center retrospective study with a relatively limited sample size, which may have introduced selection bias. Second, the follow-up period was relatively short, preventing further observation of long-term psychological status and prognosis. In addition, psychological status was mainly evaluated using self-report scales, which may involve a certain degree of subjectivity. Future multicenter, large-sample, prospective studies are needed, combined with biological indicators, brain–gut axis-related mechanisms, and long-term follow-up data, to further verify the clinical value and underlying mechanisms of SCT-based psychological support nursing in the rehabilitation management of digestive system diseases.

In conclusion, the psychological support nursing model based on Social Cognitive Theory can significantly improve anxiety and depression, enhance quality of life, shorten hospital stay, reduce complication rates, and improve nursing satisfaction in gastroenterology rehabilitation patients. This nursing model demonstrates favorable clinical application value and broad prospects for promotion.

## Data Availability

All data produced in the present work are contained in the manuscript

## Declarations

### Author Contributions

Hu Xiaoya and Li Qiong contributed equally to this work and are co-first authors. Hu Xiaoya participated in study design, data collection, statistical analysis, and manuscript drafting. Li Qiong was responsible for data extraction, follow-up management, and manuscript revision. Zhang Chunyan, as the corresponding author, supervised the study design, nursing intervention implementation, and critical revision of the manuscript. Liu Hongmei participated in clinical data collection and quality control. Liu Qiong assisted with literature review and statistical analysis. All authors read and approved the final manuscript.

### Ethics Approval and Consent to Participate

This study was approved by the Ethics Committee of Chongqing Kaizhou District People’s Hospital (Approval No. KZPH-2025-GI-021). As this was a retrospective study using anonymized clinical data, the requirement for informed consent was waived by the ethics committee.

### Consent for Publication

Not applicable.

### Availability of Data and Materials

The datasets used and/or analyzed during the current study are available from the corresponding author upon reasonable request.

## Acknowledgments

The authors would like to thank all nursing staff and patients from the Department of Gastroenterology of Chongqing Kaizhou District People’s Hospital for their support and cooperation in this study.

## STROBE Statement - Checklist of Items for Cohort Studies

**Manuscript ID: MD-D-26-12178**

*Effect of a Psychological Support Nursing Model Based on Social Cognitive Theory on Psychological Status and Rehabilitation Outcomes in Gastroenterology Rehabilitation Patients: A Retrospective Cohort Study*

| **Section/topic** | **Item** | **STROBE recommendation** | **Reported on page(s)** | **Manuscript location/comment** |
|---|---|---|---|---|
| **Title and abstract** | **1** | (a) Indicate the study's design with a commonly used term in the title or the abstract. | Page 1 | The title identifies the study as a retrospective cohort study; the abstract states that a retrospective study was conducted. |
|  |  | (b) Provide in the abstract an informative and balanced summary of what was done and what was found. | Pages 1-2 | Structured abstract reports the objective, design, participants, interventions/exposure groups, outcomes, principal results, and conclusion. |
| **Background/rationale** | **2** | Explain the scientific background and rationale for the investigation being reported. | Pages 2-3 | The Introduction describes psychological burden in gastrointestinal disease, limitations of routine psychological nursing, and the rationale for an SCT-based model. |
| **Objectives** | **3** | State specific objectives, including any prespecified hypotheses. | Page 3 | The final paragraph of the Introduction states the study objective and the outcomes of interest. No formal prespecified hypothesis is stated. |
| **Study design** | **4** | Present key elements of study design early in the paper. | Page 4 | Section 2.1 identifies a single-center retrospective cohort study with two nursing-exposure groups. |
| **Setting** | **5** | Describe the setting, locations, and relevant dates, including periods of recruitment, exposure, follow-up, and data collection. | Page 4 | Section 2.1 reports the hospital, department, admission period (January-December 2025), data source, and 3-month post-discharge follow-up. |
| **Participants** | **6** | (a) Give the eligibility criteria, and the sources and methods of selection of participants. Describe methods of follow-up. | Pages 4 and 6 | Sections 2.1-2.2 report the clinical setting, records source, eligibility criteria, allocation according to nursing intervention, and Section 2.5 reports follow-up methods. |
|  |  | (b) For matched studies, give matching criteria and number of exposed and unexposed. | **Not applicable** | The cohorts were not matched. |
| **Variables** | **7** | Clearly define all outcomes, exposures, predictors, potential confounders, and effect modifiers. Give diagnostic criteria, if applicable. | Pages 4-6 | The two nursing models and measured outcomes are described in Sections 2.3-2.4. Potential confounders/effect modifiers are not explicitly prespecified. |
| **Data sources/ measurement** | **8** | For each variable of interest, give sources of data and details of methods of assessment (measurement). Describe comparability of assessment methods if there is more than one group. | Pages 5-6 | Sections 2.4-2.5 describe SAS, SDS, SF-36, clinical outcomes, satisfaction assessment, electronic records, independent extraction, and common assessment time points. |
| **Bias** | **9** | Describe any efforts to address potential sources of bias. | **Not reported** | Selection bias is acknowledged as a limitation on pages 10-11, but no specific design or analytical method used to address bias is reported. |
| **Study size** | **10** | Explain how the study size was arrived at. | **Not reported** | The manuscript reports 140 included patients (70 per group) but does not provide a sample-size calculation or other rationale. |
| **Quantitative variables** | **11** | Explain how quantitative variables were handled in the analyses. If applicable, describe which groupings were chosen and why. | Pages 6-7 | Section 2.6 reports summary measures and statistical tests for normally and non-normally distributed continuous variables. No categorization of quantitative variables is reported. |
| **Statistical methods** | **12** | (a) Describe all statistical methods, including those used to control for confounding. | Pages 6-7 | Section 2.6 describes independent-samples t tests, Mann-Whitney U tests, chi-square/Fisher exact tests, two-sided testing, and the significance threshold. No confounder-adjusted analysis is reported. |
|  |  | (b) Describe any methods used to examine subgroups and interactions. | **Not reported** | No subgroup or interaction analysis is reported. |
|  |  | (c) Explain how missing data were addressed. | **Not reported** | The manuscript requires complete records for inclusion, but does not quantify missing data or describe an analysis-level missing-data method. |
|  |  | (d) If applicable, explain how loss to follow-up was addressed. | Pages 4 and 7 | Loss to follow-up was an exclusion criterion, and the Results state that all 140 included patients completed the 3-month follow-up. No attrition-adjustment method was required/reported. |
|  |  | (e) Describe any sensitivity analyses. | **Not reported** | No sensitivity analysis is reported. |
| **Participants** | **13** | (a) Report numbers of individuals at each stage of study (potentially eligible, examined for eligibility, confirmed eligible, included, completing follow-up, and analysed). | Pages 4 and 7 | The manuscript reports 140 included and analysed participants (70 per group) and states that all completed follow-up; numbers screened and excluded are not reported. |
|  |  | (b) Give reasons for non-participation at each stage. | **Not reported** | Exclusion criteria are given, but numbers and reasons for exclusion/non-participation are not reported. |
|  |  | (c) Consider use of a flow diagram. | **Not reported** | No participant flow diagram is included. |
| **Descriptive data** | **14** | (a) Give characteristics of study participants and information on exposures and potential confounders. | Page 7 | Table 1 presents age, sex, BMI, smoking, alcohol use, disease duration, and baseline SAS, SDS, and SF-36 scores by group. |
|  |  | (b) Indicate the number of participants with missing data for each variable of interest. | **Not reported** | Variable-level missingness is not reported. |
|  |  | (c) Summarise follow-up time (e.g., average and total amount). | Pages 4 and 7 | A uniform 3-month follow-up after discharge is reported; all included patients completed follow-up. |
| **Outcome data** | **15** | Report numbers of outcome events or summary measures over time. | Pages 7-8 | Tables 2-5 report SAS, SDS, SF-36, hospital stay, complications, and nursing satisfaction by cohort and assessment time. |
| **Main results** | **16** | (a) Give unadjusted estimates and, if applicable, confounder-adjusted estimates and their precision (e.g., 95% confidence intervals). Make clear which confounders were adjusted for and why. | Pages 7-8 | Tables 2-5 provide unadjusted group estimates and P values. Adjusted estimates and 95% confidence intervals are not reported. |
|  |  | (b) Report category boundaries when continuous variables were categorized. | **Not applicable** | No analysis that categorizes continuous variables is reported. |
|  |  | (c) If relevant, consider translating estimates of relative risk into absolute risk for a meaningful time period. | Page 8 | Absolute complication proportions at the observed follow-up are reported (8.6% vs 20.0%); no relative-risk estimate is presented. |
| **Other analyses** | **17** | Report other analyses done (e.g., subgroup, interaction, and sensitivity analyses). | **Not reported** | No additional subgroup, interaction, or sensitivity analyses are reported. |
| **Key results** | **18** | Summarise key results with reference to study objectives. | Pages 8-10 | The Discussion summarizes improvements in psychological status, quality of life, hospital stay, complications, and satisfaction in relation to the stated objective. |
| **Limitations** | **19** | Discuss limitations of the study, taking into account sources of potential bias or imprecision. Discuss both direction and magnitude of any potential bias. | Pages 10-11 | The manuscript discusses the single-center retrospective design, limited sample size, selection bias, short follow-up, and self-report subjectivity. The likely direction/magnitude of bias is not quantified. |
| **Interpretation** | **20** | Give a cautious overall interpretation of results considering objectives, limitations, multiplicity of analyses, results from similar studies, and other relevant evidence. | Pages 8-11 | Results are interpreted in relation to SCT, relevant literature, possible mechanisms, clinical implications, and stated limitations. |
| **Generalisability** | **21** | Discuss the generalisability (external validity) of the study results. | Pages 10-11 | The single-center and limited-sample constraints are acknowledged, and multicenter, large-sample prospective validation is recommended. External validity is addressed indirectly. |
| **Funding** | **22** | Give the source of funding and the role of the funders for the present study and, if applicable, for the original study on which the present article is based. | Page 11 | The funder and grant number are reported. The role of the funder is not stated. |

**Note:** Page numbers refer to the submitted 14-page manuscript supplied for this checklist. 'Not reported' identifies information that is not present in the current manuscript; it is not a substituted or inferred page citation.

